# Screening for eating disorder risk in pregnancy and postpartum: Co-design and psychometric evaluation of a brief digital tool (IOI-SP)

**DOI:** 10.64898/2026.12.02.26369332

**Authors:** Ashlea Hambleton, Maureen Moerbeck, Marcellinus Kim, Bronwyn Carroll, Kyra A Sim, Emma Bryant, Sarah Maguire

## Abstract

**Purpose:** To co-design and evaluate a brief digital screener for eating disorder risk in the perinatal population (IOI-SP) adapted from the InsideOut Screener (IOI-S), ensuring its acceptability, sensitivity to pregnancy and postpartum experiences, and future feasibility for routine perinatal care.

**Methods:** A two-phase study was conducted to adapt and validate the IOI-SP. Adaptation was developed through an iterative co-design process involving individuals with lived experience of perinatal eating disorders, clinicians, and researchers, with content validity assessed throughout. The IOI-SP was administered to a community-based, non-clinical sample of pregnant and postpartum individuals. A cross-sectional survey design with a test-retest sub-study was used to examine the psychometric properties. Psychometric evaluation included assessment of internal consistency reliability and concurrent validity against the optimised EDE-Q.

**Results:** Of 393 individuals who accessed the survey, 258 completed all study measures and were included in analyses. Participants were predominantly female (98.8%), Australian-born (83.3%), highly educated (85.7%), and postpartum (72.8%). The IOI-SP demonstrated strong concurrent validity with the optimised EDE-Q (r = 0.86) and achieved 84.0% sensitivity, 87.4% specificity, 76.4% positive predictive value, and 91.8% negative predictive value. Test-retest reliability was strong (r = 0.84), with substantial categorical agreement (κ = 0.646).

**Conclusion:** The IOI-SP is a brief, co-designed digital screener that demonstrated good validity and reliability for identifying eating disorder risk across pregnancy and the postpartum period, warranting further evaluation in routine clinical care.

**Article Highlights:** The IOI-SP accurately identified people at risk of ED in pregnancy and postpartum.

The first ED screener for pregnancy and postpartum that has been co-designed with people with lived experience.

Working with people with lived experience helped make the tool’s language safe, relevant, and easy to relate to.

Being a brief 2-minute digital tool means that it could support earlier identification and access to care.

## Introduction

Eating disorders (EDs) are serious mental health conditions characterised by persistent disturbances in eating behaviours and related thoughts and emotions, with significant consequences for physical health, psychological wellbeing, and quality of life (Beating Eating Disorders 2015; Hambleton et al. 2022). The perinatal period, encompassing pregnancy and up to 2 years postpartum (Ahrens et al. 2023; Sroggins et al. 2024) represents a time of heightened vulnerability for the onset, recurrence, and exacerbation of EDs (Petterson et al. 2016; Dutta and Deshmukh 2022). Research suggests that EDs affect between 4–8% of pregnant and 9–13% of postpartum individuals (Petterson et al. 2016; Çiçekoğlu Öztürk et al. 2024; Call et al. 2026), with subclinical disordered eating behaviours occurring at substantially higher rates (Petterson et al. 2016).

The consequences of undetected and untreated perinatal EDs extend beyond the individual. Restrictive and dysregulated eating behaviours during pregnancy are associated with adverse obstetric outcomes including insufficient gestational weight gain, preterm birth, and small-for-gestational-age infants (Dutta and Deshmukh 2022; Zhang et al. 2024). Postpartum, EDs have been linked to difficulties with infant feeding, disrupted mother-infant bonding, increased risk of perinatal psychiatric conditions and the intergenerational transmission of disordered eating (Dutta and Deshmukh 2022, Mah et al. 2021). Given this burden, early identification is crucial, yet EDs remain critically under-detected within perinatal care.

Formal screening for EDs is not routinely embedded within perinatal care pathways, in part due to limited availability and implementation of brief, validated screening tools tailored to pregnant and postpartum populations (Dunford et al. 2026). Existing screening tools validated in general populations have demonstrated limited utility in perinatal contexts, failing to account for the normative physiological and psychological changes of pregnancy and early parenthood that can mask or mimic ED symptomatology (Bannatyne et al. 2021; Ecob et al. 2025). Further, screening opportunities are hindered by clinician reports of limited guidance on safe assessment approaches (Ecob et al. 2025) due to limited training in ED identification, uncertainty about how to raise concerns sensitively, and constrained consultation time (Bye et al. 2018). Equally, perinatal individuals experiencing EDs often do not disclose symptoms unprompted, as a result of perceived or experienced stigma, shame, or fear of judgment regarding their capacity to parent (Bye et al. 2018).

A small but growing body of work has begun to address this gap through perinatal-specific ED screening instruments (Bannatyne 2018; Claydon et al. 2022). However, these tools have generally been designed for either pregnancy or the postpartum period rather than both, are lengthy for a time when respondents carry a heavy cognitive and emotional load and have largely been developed without meaningful input from people with lived experience of perinatal EDs. Each limitation may undermine acceptability, content validity, and clinical utility across the perinatal period. Co-designing with lived experience offers a way to address these limitations by ensuring that items reflect how EDs are actually experienced in pregnancy and early parenthood, that language is acceptable and non-stigmatising, and that the format and delivery mode suit the intended population (Maguire et al. 2026).

Digital delivery of screeners presents a particularly promising avenue in perinatal healthcare. Given the widespread use of smartphones and digital health platforms, and evidence that digital approaches can improve accessibility, while increasing willingness to disclose sensitive information (Reilly et al. 2026), a digitally administered ED screener could enhance both reach and effectiveness of screening. Brief tools that only take a few minutes to complete may also encourage greater participation and higher response rates than longer instruments (Guo et al. 2016). Furthermore, integration of a brief screening tool within existing digital perinatal health infrastructure offers potential for scalable, low-burden implementation across diverse care settings.

This study builds on the InsideOut Institute Screener (IOI-S) (Bryant et al. 2021), a brief digital screener for ED risk which has been subsequently tested in primary care settings (Bryant et al. 2024). The IOI-S has since been disseminated nationally across Australian youth and adult mental health services (Bryant et al. 2024). Services have increasingly asked to use it in perinatal care. However, the IOI-S was developed for general populations, and its items do not account for the normative changes in body, appetite, and eating that accompany pregnancy and early parenthood, so its validity in this context could not be assumed. We therefore describe the co-design and psychometric properties of a perinatal adaption, the InsideOut Institute Screener for the Perinatal period (IOI-SP). Working in partnership with people with lived experience of perinatal EDs, clinicians, and researchers, we adapted the IOI-S to be sensitive to presentations across pregnancy and the postpartum period, acceptable to those screened, and feasible in routine perinatal care. We report the iterative co-design process, the content validity of the adapted tool, and its reliability and concurrent validity in a community-based, non-clinical sample.

## Methods

This study employed a two-phase design to develop and validate a perinatal adaptation of the IOI-S (Bryant et al. 2021; Bryant et al. 2024). First, a lived experience led co-design phase to establish content validity and appropriateness of the screener for the perinatal context, followed by a psychometric validation phase. The study was conducted in accordance with the ethical approval granted by The University of Sydney Human Research Ethics Committee (2024/HE001604). All participants provided informed electronic consent prior to participation. The authors followed the Standards for Reporting of Diagnostic Accuracy Studies 2015 (STARD) guidelines (Cohen et al. 2016) (Supplementary 1).

## Phase 1: Co-Design

Four semi-structured co-design workshops were conducted online via Zoom Workplace with 12 individuals who identified as having lived experience of an ED during their perinatal period (pregnancy and/or postpartum). The co-design methodology positioned participants as active partners in the review and adaptation of the IOI-S. Workshops were co-facilitated by a Clinical Psychologist and Researcher (AH) with expertise in ED assessment and treatment and the lead of the IOI Lived Experience stream (BC).

Before the workshop, participants completed a pre-workshop demographic questionnaire. The facilitation approach was semi-structured, guided by a workshop facilitation guide. It prioritised participant-led discussion and responsive enquiry. Workshops generally explored participants’ views on the feasibility, acceptability, appropriateness of the IOI-S items for the perinatal population, and whether any adaptations were required to improve suitability. Following the workshops, a summary of key outcomes and learnings were synthesised and made available to participants for review and provide anonymous comments.

Participants were recontacted following the analysis of the IOI-SP to voluntarily provide comment on the research team’s development of screener outcome categories and consumer guidance on next steps following screening.

## Phase 2: Validation of the InsideOut Institute Screener for the Perinatal period

### Design

A cross-sectional survey design with a test-retest sub-study was used to examine the psychometric properties. Participants completed an online survey battery at time 1 (T1). A randomly selected subsample (approximately 30%) was invited to complete the IOI-SP a second time at time 2 (T2), approximately 14 days after initial testing, to examine test-retest reliability.

### Participants

Individuals aged 16 years or older who were currently pregnant or within 24 months postpartum were eligible to participate. Exclusion criteria were an inability to communicate in English and a lack of access to a device with sufficient internet connectivity to complete the online survey.

### Recruitment

Participants were recruited through the same multi-channel strategy as Phase 1, via the InsideOut Lived Experience Working Group, paid social media advertising, and community-based flyer distribution through the research team’s clinical and organisational networks. All recruitment material directed potential participants to a dedicated study webpage, linked to the Participant Information and Consent Forms.

### Measures

The baseline survey battery consisted of a demographic questionnaire, the IOI-SP and the optimised version (Petterson et al. 2016) of the extensively validated Eating Disorders Examination Questionnaire (EDE-Q) (Fairburn 2008).

#### Demographic Questionnaire

A purpose-designed questionnaire captured sociodemographic factors, maternal health history, and mental health history.

#### InsideOut Institute Screener for the Perinatal period

The IOI-SP is a six-item digital screener adapted from the original IOI-S (Bryant et al. 2021; Bryant et al. 2024) for use in perinatal populations (Supplementary 2). As is the case in the IOI-S, the items are rated on a 5-point Likert scale ranging from 1 = “never” to 5 = “all the time”, except for question 1 where 1 = “worry and stress free” and 5 is “full of worry and stress”. Responses are summed to yield a score between 6 and 30 points, with increased scores reflecting higher ED risk. The screener takes approximately 2 minutes to complete. Adaptations to the screener preamble and items arising from Phase 1 co-design were incorporated (Supplementary 3). The IOI-SP was completed at both T1 and T2 (retest subsample).

#### Optimised Eating Disorder Examination Questionnaire

Given the absence of a validated gold-standard assessment for EDs in the perinatal period, the optimised perinatal version of the EDE-Q (optimised EDE-Q) was used as the primary criterion measure (Petterson et al. 2016). This 14-item adaptation removes items from the original EDE-Q identified as problematic for use during pregnancy and postpartum (Petterson et al. 2016), and was identified as the best-available comprehensive assessment for this population by a recent systematic review (Bannatyne et al. 2021; Stephens et al. 2025). The optimised EDE-Q was administered at T1 only.

### Sample Size

Sample size calculations followed established algorithms for single-test diagnostic accuracy studies. Based on an alpha of 0.05, power of 0.80, sensitivity of 0.90, specificity of 0.80, marginal error of 0.10, and a conservative population prevalence estimate of 10%, a minimum sample of n = 346 was required. Given the anticipated recruitment bias toward individuals with ED histories, an interim analysis was pre-specified at a minimum of n = 173, reflecting a prevalence estimate of 20%. If interim prevalence exceeded 20%, the investigator group reserved the right to meet and consider early stopping of recruitment based on statistical adequacy, sample heterogeneity, and model stability.

### Statistical Analysis

Data were exported from Research Electronic Data Capture to IBM SPSS Version 26 and STATA Version 15 for analysis. Descriptive statistics were used to characterise the sample and summarise distributions across all measures. Test-retest reliability was evaluated using Pearson’s correlation coefficients and Cohen’s Kappa between T1 and T2 IOI-SP scores. Interim exploratory analysis with confusion matrix and Pearson chi-squared was completed between optimised EDE-Q and IOI-SP when sample size was beyond 50% of minimum sample size from sample size calculations. Following completion of data collection, initial exploratory analysis included correlation of the total sums of the optimised EDE-Q and IOI-SP scores as well as confusion matrix, Pearson chi-squared, and a logistic regression to assess magnitude of correlation.

## Results

Of the 393 people who accessed the online survey, 273 provided consent to participate. Of those, 15 did not complete questionnaires and 258 completed all measures to be included in the analyses.

## Participant Characteristics

Almost all participants identified as female (98.8%), were born in Australia (83.3%), did not identify as Aboriginal or Torres Strait Islander (97.3%), were educated at a minimum of undergraduate level (85.7%), and were in a relationship (95.3%). Almost 18% of participants self-identified as neurodivergent, 9.3% identified as LGBTQIA+, and 7.0% identified as culturally and linguistically diverse or a refugee or asylum seeker. Over two-thirds of participants (70.2%) reported having never received an ED diagnosis.

Just over one quarter of participants were currently pregnant, the remaining reporting to be within 2 years postpartum. The average number of known pregnancies was 2.12, and the average number of live births was 1.25. Of the participants currently pregnant, 7.8% reported to be experiencing antenatal anxiety, 4.3% reported to be experiencing anaemia, 2.7% reported antenatal depression, 2.3% reported hyperemesis gravidarum, and 1.9% reported to be diagnosed with gestational diabetes. Of those who have given birth, 24.0% reported to have a perineal tear, 17.1% reported birth trauma, and 16.3% reported excessive bleeding/haemorrhage during birth. Postpartum, just under half of the participants (46.5%) reported breastfeeding difficulties, 33.7% reported postnatal anxiety, 26.0% reported postnatal depression, and 15.5% reported other psychiatric difficulties.

### Validity

The optimised EDE-Q and IOI-SP scores were strongly correlated (Pearson r = 0.86, Figure 1) with a broadly linear relationship and minor deviation at lower scores on the LOWESS. Against the optimised EDE-Q criterion (Table 3, n = 248) the "High" result category on the IOI-SP had a sensitivity of 84.0% (95% CI 74.5–90.4), specificity of 87.4% (95% CI 81.5–91.6), positive predictive value of 76.4% (95% CI 66.6–84.0), and negative predictive value of 91.8% (95% CI 86.5–95.2) with an odds of 36.4 (p < 0.001 and 95% CI 17.2 to 76.9).

**Table 1.** Demographics of participants

|  | **n (%)** |
|---|---|
| **Identified gender** |  |
| Female | 255 (98.8%) |
| Non-Binary | 3 (1.2%) |
| **Born in Australia** | 215 (83.3%) |
| **Aboriginal or Torres Strait Islander** |  |
| Aboriginal | 6 (2.3%) |
| Torres Strait Islander | 0 (0%) |
| Prefer not to say | 1 (0.4%) |
| No | 251 (97.3%) |
| **Highest level of education** |  |
| Primary school | 2 (0.8%) |
| Secondary school | 9 (3.5%) |
| TAFE, College, Apprenticeship | 26(10.1%) |
| Undergraduate | 81 (31.4%) |
| Postgraduate | 140 (54.3%) |
| **Relationship status** |  |
| Single | 12 (4.7%) |
| Relationship, not married | 69 (26.7%) |
| Married | 177 (68.6%) |
| **Minority group** |  |
| Culturally and linguistically diverse | 16 (6.2%) |
| LGBTQIA+ | 24 (9.3%) |
| Refugee or asylum seeker | 2 (0.8%) |
| Person with a disability | 8 (3.1%) |
| Financial/social disadvantage | 4 (1.6%) |
| Neurodivergent (self-identified) | 46 (17.8%) |
| None | 176 (68.2%) |
| Prefer not to say | 6 (2.3%) |
| **Eating disorder diagnosis (self-report)** |  |
| No, never | 181 (70.2%) |
| Yes, previously but not currently | 53 (20.5%) |
| Yes, currently | 16 (6.2%) |
| Unsure | 5 (1.9%) |
| Did not answer | 3 (1.2%) |

*LGBTIQ+* lesbian, gay, bisexual, transgender, gender diverse, intersex, and queer. *n* number. *TAFE* Technical and Further Education

**Table 2.** Perinatal factors of participants

|  | **n (%)** |
|---|---|
| **Currently pregnant** | 70 (27.2%) |
| Mean pregnancies (range) | 2.12 (0–8) |
| Mean live births (range) | 1.25 (0–4) |
| **Current pregnancy complications** |  |
| Hyperemesis gravidarum | 6 (2.3%) |
| Anaemia | 11 (4.3%) |
| Gestational diabetes | 5 (1.9%) |
| Antenatal anxiety | 20 (7.8%) |
| Antenatal depression | 7 (2.7%) |
| Other | 8 (3.1%) |
| **Birth complications** |  |
| Shorter birth length | 19 (7.4%) |
| Longer birth length | 16 (6.2%) |
| Low birth weight | 18 (7.0%) |
| Low APGAR score at 1 minute | 20 (7.8%) |
| Birth trauma | 44 (17.1%) |
| Shoulder dystocia | 8 (3.1%) |
| Perineal tears | 62 (24.0%) |
| Excessive bleeding/haemorrhage | 42 (16.3%) |
| **Postpartum complications** |  |
| Excessive bleeding/haemorrhage | 31 (12.0%) |
| High blood pressure/hypertension | 15 (5.8%) |
| Incontinence | 37 (14.3%) |
| Haemorrhoids | 63 (24.4%) |
| Infection/wound complications | 18 (7.0%) |
| Postnatal anxiety | 87 (33.7%) |
| Postnatal depression | 67 (26.0%) |
| Breastfeeding difficulties | 120 (46.5%) |
| Other psychological difficulties (including ongoing trauma from birth and postpartum psychosis) | 40 (15.5%) |

*n* number

**Table 3.** Confusion matrix comparing Optimised Eating Disorders Examination Questionnaire and InsideOut Institute Screener for the Perinatal period thresholds

|  | **InsideOut Institute Screener for the Perinatal period** |  |  |  |
|  |  | High | Low | Total |
|---|---|---|---|---|
| **Optimised EDE-Q** | Eating disorder | 68 | 21 | 89 |
|  | No eating disorder | 13 | 146 | 159 |
|  | Total | 81 | 167 | 248 |

*EDE-Q* Eating Disorders Examination Questionnaire.

**Figure 1.**
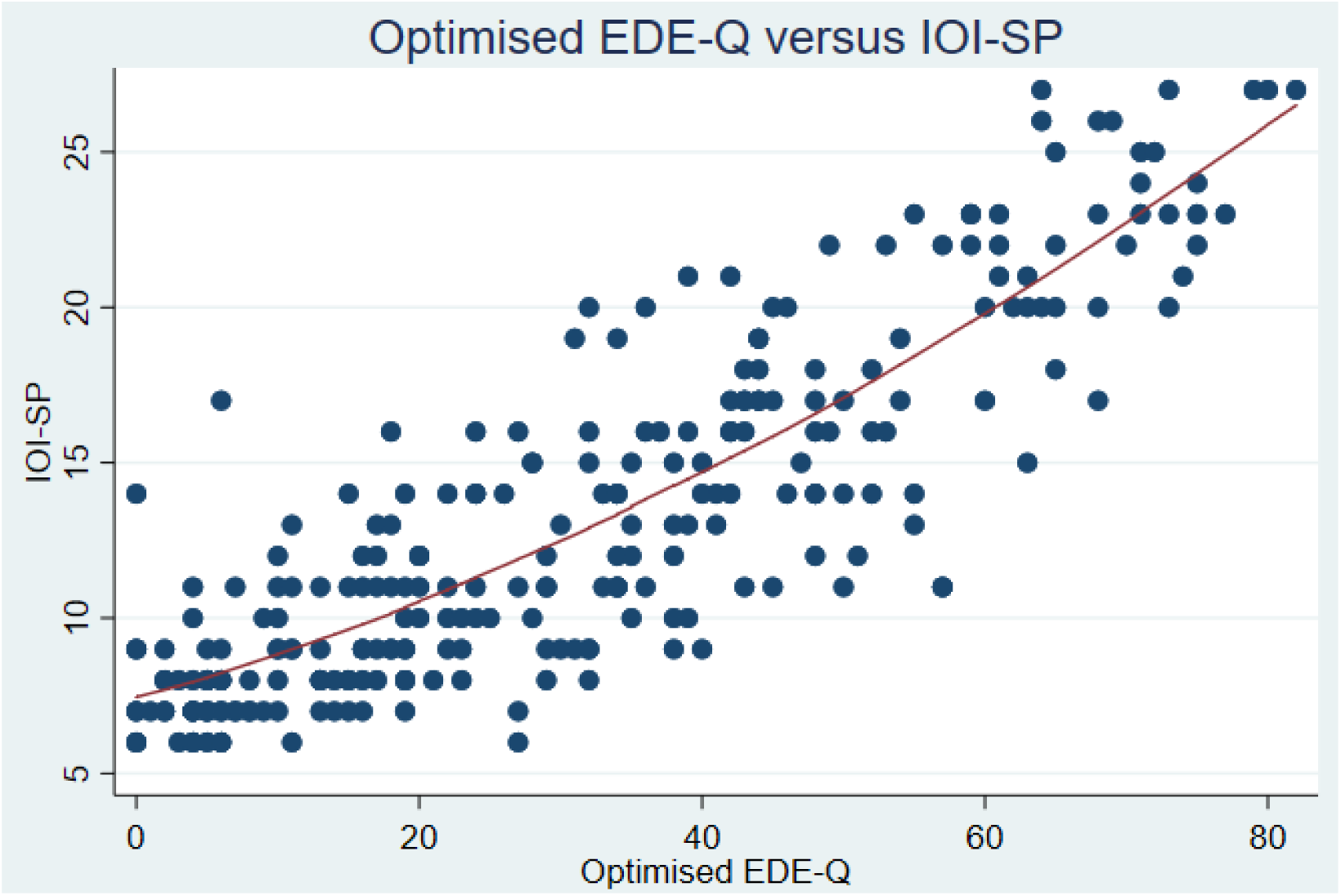
Scatterplot of optimised Eating Disorders Examination Questionnaire versus InsideOut Institute Screener for the Perinatal period with a the LOWESS

*EDE-Q* Eating Disorders Examination Questionnaire. *IOI-SP EDE-Q* InsideOut Institute Screener for the Perinatal period

## Reliability

A subsample of 79 participants were invited to the 2-week retest of the IOI-SP, completing it a mean of 32 days post baseline (range 20–45). Total scores were strongly correlated across time (r = 0.84).

Categorical agreement was substantial (Cohen’s Kappa = 0.646). Agreement is expected to be lower for categories than for total scores, since dichotomising discards information and small changes near a threshold can alter category, and an interval of about a month in the perinatal period also allows genuine change.

## Outcome Development and Lived Experience Review

Partnership and consultation with the lived experience codesign group continued throughout the validation phase. The lived experience group described the four outcome categories (low, medium, high, and showing signs) of the IOI-S as less helpful, indicating that it is unclear what these practically mean. Clinical members of the research team similarly felt that from an implementation perspective, a yes/no binary outcome would be more helpful to indicate whether risk was or was not present. To this end, the team sought further consultation with the lived experience group on the most appropriate language for a yes/no outcome. Consensus was achieved to amend the results to be action-based to indicate whether the user should continue to ‘Monitor’ or ‘Take Action’ (Supplementary 4).

## Discussion

Detecting EDs during pregnancy and postpartum is critical for prompt referral to appropriate management and treatment during a period of heightened physical and psychiatric vulnerability. This study describes the codesign and validation of the IOI-SP, a six-item digital screener for ED risk across the perinatal period. Against the optimised EDE-Q criterion, the IOI-SP showed a sensitivity of 84% and a specificity of 87%, with high internal consistency. To our knowledge, it is the first perinatal ED screening instrument designed for use in both pregnancy and postpartum that is developed through an iterative lived experience-led co-design process. Accuracy was comparable to that reported for the IOI-S (Bannatyne et al. 2021; Ecob et al. 2021) in general and clinical populations, suggesting the perinatal adaptations did not materially reduce its ability to identify risk.

Over one-third of participants (38%) screened at moderate to high risk. This should not read as a prevalence estimate but likely reflect recruitment strategies given that 27% reported a current or past ED diagnosis, indicating a sample with heightened ED prevalence compared to general population. The optimised EDE-Q also captures a broader spectrum of cognitions and behaviours than diagnostic algorithms and subclinical presentations are common in the perinatal period (Çiçekoğlu Öztürk et al. 2024) alongside increased risk factors such as bodily change, appearance pressure, and early parenthood demands (Ahrens et al. 2023; Scroggins et al. 2024). The high rates of co-occurring perinatal mental health conditions observed in this sample, including postnatal anxiety (39.7%) and postnatal depression (29.9%), further suggest that this population carries a substantial mental health burden warranting systematic attention in routine care.

A distinguishing feature of the IOI-SP is the involvement of individuals with lived experience as active co-designers of the instrument in both its original (IOI-S) and adapted (IOI-SP) forms. The four co-design workshops generated adaptations to the preamble and item wording of the IOI-S, ensuring that the language of the tool is sensitive to the specific phenomenology of EDs during pregnancy and the postpartum period. Participants identified areas where existing wording risked pathologising normative perinatal experiences or risked triggering shame and concealment often experienced by perinatal individuals with EDs (Call et al. 2026).

The co-design approach also has important implications for the acceptability and content validity of screening tools from the perspective of those being screened. Research demonstrates that involving people with lived experience in the development of outcome measures improves relevance, comprehensiveness, clarity, and acceptability (Weiring et al. 2017; Mokkink et al. 2025; Molloy et al. 2025). Screening tools developed without meaningful consumer involvement may be more likely to employ language, assumptions or framings that do not fully resonate with the lived experiences of perinatal individuals, potentially reducing acceptability and limiting the accuracy of symptom disclosure. By contrast, the iterative nature of the co-design process, including the member-checking step in which workshop participants reviewed and commented on outcome categories and the relevant clinical advice provided, supports the likelihood that the IOI-SP’s items will be experienced as relevant, safe, and respectful.

## Implications for Practice and Policy

The IOI-SP was designed for digital administration, reflecting both the digital health context in which it was developed and the growing evidence base for digital screening in perinatal mental health (Reilly et al. 2026). The brevity of the tool, taking approximately 2 minutes to complete, and its compatibility with standard digital survey platforms make it well-suited for integration into existing digital perinatal health touchpoints, including antenatal booking systems and maternal health clinical management applications. The potential scalability of digital administration is particularly significant given the documented constraints on clinician time and confidence in ED identification (Call et al. 2026), as a digitally embedded screener could function upstream of the clinical encounter, flagging risk prior to consultation and enabling more targeted, confident follow-up.

A further consideration is the evidence suggesting that digital disclosure of sensitive health information may be facilitated by increased privacy, greater perceived anonymity, and reduced perceived social judgment when compared to face-to-face interactions, particularly when discussing issues that carry stigma (Shakespeare et al. 2003; Chang et al. 2012; Lenert et al. 2024). For EDs specifically, which are often associated with high levels of shame, underreporting, and delays in help seeking (Doley et al. 2017; Wall et al. 2024), the digital format may reduce barriers to honest responding.

## Limitations

Several limitations should be acknowledged. First, the criterion was a self-report questionnaire (the optimised EDE-Q, [Bye et al. 2018; Çiçekoğlu Öztürk et al. 2024]) completed in the same session as the IOI-SP, so shared method variance may have inflated agreement, and our estimates describe agreement with a symptom measure rather than diagnosis. Structured diagnostic interviews exist but have not been validated for the perinatal period and were not feasible here; future work should include interview-verified accuracy in a subsample. Second, the sample was predominantly highly educated, married, and Australian-born recruited through lived experience networks and social media, limiting generalisability to more diverse perinatal populations who face compounded risk and barriers to care (Hazzard et al. 2020; Nagata et al. 2020; Burnette et al. 2024; Williams-Ridgway et al. 2025; Burke et al. 2026; Emmanuel et al. 2026). Third, only 27% of participants were currently pregnant, so antenatal performance is less precisely estimated than postnatal. Fourth, we did not compare the IOI-SP with the original IOI-S or other perinatal screeners, so we cannot attribute its performance to the codesign process.

## Conclusion

The IOI-SP is a brief, co-designed digital screener adapted from the IOI-S for use in both pregnancy and the postpartum period. In this community-based sample. It showed good specificity, moderate sensitivity and strong agreement with an optimised EDE-Q criterion. Additionally, its scores and risk categories were reasonably consistent over approximately 1-month. These findings suggest that the tool can identify perinatal ED risk. Interview-verified accuracy and prospective evaluation in maternity and child health settings, including implementation outcomes and referral pathways, are needed to support routine use at scale.

## Statements and Declarations

None of the authors have competing interests to declare that are relevant to the content of this article.

## Data Availability

All data produced in the present work are contained in the manuscript

---

**Supplementary 1.** . STARD Checklist

| **Section & Topic** | **No** | **Item** | **Reported on page #** |
|---|---|---|---|
| **TITLE OR ABSTRACT** |  |  |  |
|  | **1** | Identification as a study of diagnostic accuracy using at least one measure of accuracy<br>(such as sensitivity, specificity, predictive values, or AUC) | 2 |
| **ABSTRACT** |  |  |  |
|  | **2** | Structured summary of study design, methods, results, and conclusions<br>(for specific guidance, see STARD for Abstracts) | 2 |
| **INTRODUCTION** |  |  |  |
|  | **3** | Scientific and clinical background, including the intended use and clinical role of the index test | 4–6 |
|  | **4** | Study objectives and hypotheses | 5–6 |
| **METHODS** |  |  |  |
| *Study design* | **5** | Whether data collection was planned before the index test and reference standard were performed (prospective study) or after (retrospective study) | 8 |
| *Participants* | **6** | Eligibility criteria | 8 |
|  | **7** | On what basis potentially eligible participants were identified (such as symptoms, results from previous tests, inclusion in registry) | 8 |
|  | **8** | Where and when potentially eligible participants were identified (setting, location and dates) | 8 |
|  | **9** | Whether participants formed a consecutive, random or convenience series | 8 |
| *Test methods* | **10a** | Index test, in sufficient detail to allow replication | 8–9 |
|  | **10b** | Reference standard, in sufficient detail to allow replication | 8–9 |
|  | **11** | Rationale for choosing the reference standard (if alternatives exist) | 9 |
|  | **12a** | Definition of and rationale for test positivity cut-offs or result categories<br>of the index test, distinguishing pre-specified from exploratory | 9 |
|  | **12b** | Definition of and rationale for test positivity cut-offs or result categories<br>of the reference standard, distinguishing pre-specified from exploratory | 9 |
|  | **13a** | Whether clinical information and reference standard results were available<br>to the performers/readers of the index test | 8 |
|  | **13b** | Whether clinical information and index test results were available<br>to the assessors of the reference standard | 8 |
| *Analysis* | **14** | Methods for estimating or comparing measures of diagnostic accuracy | 9–10 |
|  | **15** | How indeterminate index test or reference standard results were handled | n/a |
|  | **16** | How missing data on the index test and reference standard were handled | 9–10 |
|  | **17** | Any analyses of variability in diagnostic accuracy, distinguishing pre-specified from exploratory | 9–10 |
|  | **18** | Intended sample size and how it was determined | 9 |
| **RESULTS** |  |  |  |
| *Participants* | **19** | Flow of participants, using a diagram | N/A |
|  | **20** | Baseline demographic and clinical characteristics of participants | 11–12 |
|  | **21a** | Distribution of severity of disease in those with the target condition | 12–13 |
|  | **21b** | Distribution of alternative diagnoses in those without the target condition | 12–13 |
|  | **22** | Time interval and any clinical interventions between index test and reference standard | 14–15 |
| *Test results* | **23** | Cross tabulation of the index test results (or their distribution)<br>by the results of the reference standard | 13–14 |
|  | **24** | Estimates of diagnostic accuracy and their precision (such as 95% confidence intervals) | 13–15 |
|  | **25** | Any adverse events from performing the index test or the reference standard | N/A |
| **DISCUSSION** |  |  |  |
|  | **26** | Study limitations, including sources of potential bias, statistical uncertainty, and generalisability | 18 |
|  | **27** | Implications for practice, including the intended use and clinical role of the index test | 17 |
| **OTHER INFORMATION** |  |  |  |
|  | **28** | Registration number and name of registry | N/A |
|  | **29** | Where the full study protocol can be accessed | N/A |
|  | **30** | Sources of funding and other support; role of funders | N/A |

**Supplementary 2.** InsideOut Institute Screener for the Perinatal period (IOI-SP) Pregnancy and the postnatal period can bring changes in how you think and feel about food, eating, and your body. The IOI-SP is a six-question screening tool developed with people who have lived experience of eating disorders during this time. It is designed to help identify whether additional information, resources, or support may be helpful. Please answer these questions based on your experience, trying to separate any symptoms or changes caused by pregnancy-related medical conditions (such as morning sickness or gestational diabetes). This is a brief screening tool and is not a full assessment. It does not replace professional medical or mental health care. This screening tool does not screen for ARFID, Pica or Rumination Disorder. If you have any concerns about symptoms related to these conditions, or if you have any other concerns or are finding things difficult or distressing, please seek support from a qualified health professional. To learn more about the different types of eating disorders by visiting our resource library.

|  |
|---|
| **Item 1** |
| How is your relationship with food? |
| *For example: is food and eating worry free, or is it full of worry and stress?* |
| 1. Worry and stress free |
| 2. A bit problematic |
| 3. Moderately problematic |
| 4. Very problematic |
| 5. Full of worry and stress |
| **Item 2** |
| Does your weight, body or shape (including anticipated and actual changes in these) make you feel bad about yourself or cause you distress? |
| *For example: the number on the scale, the shape of your body or a part of your body.* |
| 1. Never |
| 2. A little bit |
| 3. Sometimes |
| 4. Quite a bit |
| 5. All the time |
| **Item 3** |
| Do you feel like food, weight or your body shape dominates your life*? |
| *For example: experiencing constant thoughts about food, weight or your body*. |
| 1. Never |
| 2. A little bit |
| 3. Sometimes |
| 4. Quite a bit |
| 5. All the time |
| ADD A POP UP |
| * to a degree that is constant, upsetting and relentless |
| **Item 4** |
| Do you feel anxious or distressed when you are not in control of your food or exercise*? |
| *For example: when others cook or prepare food for you, when eating out, or when not able to exercise in the way you normally would* |
| 1. Never |
| 2. A little bit |
| 3. Sometimes |
| 4. Quite a bit |
| 5. All the time |
| POP UP |
| * The level of distress surpasses the level of awareness you may hold during pregnancy/post-partum regarding food safety and hygiene (e.g., unsafe foods, managing allergies, safe milk storage and preparation) |
| **Item 5** |
| Do you ever *fear* or feel that you will not be able to stop eating or have lost control around food? |
| *For example: feeling that you have no control around food, that you binge eat or fear that you will binge eat.* |
| 1. Never |
| 2. A little bit |
| 3. Sometimes |
| 4. Quite a bit |
| 5. All the time |
| **Item 6** |
| When you think you have eaten too much, do you do anything to make up for it? |
| *For example: reducing your food intake, changing your exercise, engaging in compensation behaviours.* |
| 1. Never |
| 2. A little bit |
| 3. Sometimes |
| 4. Quite a bit |
| 5. All the time |

**Supplementary 3.** Changes from InsideOut Institute Screener for the Perinatal period application discussed and agreed in codesign phase In the IOI-SP column, **bold** type marks wording added or changed relative to the IOI-S. In the IOI-S column, <u>underlined</u> text marks wording that was removed or replaced. Wholly new or replaced passages are described in the “Change made” column. Original wording is taken from the 2018 version of the IOI-S (Bryant et al. 2021).

| **Element** | **Original InsideOut Institute Screener (2018)** | **InsideOut Institute Screener for the Perinatal period (co-designed)** | **Changes made** |
|---|---|---|---|
| **Title** | INSIDEOUT INSTITUTE SCREENER (IOI-S) (2018) | The InsideOut Screener for the Perinatal Period (IOI-SP) | **Renamed.** Title now identifies the perinatal version. |
| **Opening framing** | – | Pregnancy and the postnatal period can bring changes in how you think and feel about food, eating, and your body. | **Added.** New perinatal framing, acknowledging that food, eating, and the body often carry new or intensified meaning in this period. |
| **Description and purpose** | The IOI-S is a digital screening tool designed to assess broad eating disorder risk and symptomatology, validated for individuals aged 14 and over. It covers six facets of common eating disorder psychopathology including an individual’s relationship with food, the extent to which body shape and weight determines self-worth, preoccupation with food or body weight, food-related anxiety, loss of control over eating, and compensatory behaviour. | The IOI-SP is a six-question screening tool developed with people who have lived experience of eating disorders during this time. It is designed to help identify whether additional information, resources, or support may be helpful. | **Replaced.** Clinical description removed (age range of validation and list of the six facets). Replaced with parent-baby framing, acknowledgement of a range of feelings, a co-design statement, and signposting to resources and support. |
| **Pregnancy-related conditions** | – | Please answer these questions based on your experience, trying to separate any symptoms or changes caused by pregnancy-related medical conditions (such as morning sickness or gestational diabetes). | **Added.** New instruction to respond independently of pregnancy-related medical conditions. |
| **Scope and disclaimer** | It is not a diagnostic tool or comprehensive assessment, but can be used to indicate further assessment for likely eating disorder where an individual scores 19 or above (out of 30). The IOI-S is not a substitute for professional clinical advice. You should always seek the advice of a qualified health professional with any questions you have regarding your health. Do not disregard professional medical advice or delay seeking treatment because of any result provided by the screener. | This is a brief screening tool and is not a full assessment. It does not replace professional medical or mental health care. This screening tool does not screen for ARFID, pica or rumination disorder. If you have any concerns about symptoms related to these conditions, or if you have any other concerns or are finding things difficult or distressing, please seek support from a qualified health professional. To learn more about the different types of eating disorders by visiting our resource library. | **Reworded.** Rewritten in the second person. Removed the reference to a diagnostic tool, the score threshold for further assessment and the instruction not to disregard advice or delay treatment. Added an invitation to seek support if the experience feels difficult or distressing. |
| **Item 1** | How is your relationship with food?<br>(For example: is food and eating worry free, or is it full of worry and stress?). | How is your relationship with food?<br>For example: is food and eating worry free, or is it full of worry and stress? | **Unchanged.** |
| **Item 2** | Does your weight, body or shape make you feel bad about yourself?<br>(For example: the number on the scale, the shape of your body or a part of your body). | Does your weight, body or shape **(including anticipated and actual changes in these)** make you feel bad about yourself **or cause you distress**?<br>For example: the number on the scale, the shape of your body or a part of your body. | **Reworded.** Parenthetical added referring to anticipated and actual changes in weight, body or shape. “or cause you distress” added to the stem. Example unchanged. |
| **Item 3** | Do you feel like food, weight or your body shape dominates your life?<br>(For example: experiencing constant thoughts about food, weight or your body). | Do you feel like food, weight or your body shape dominates your life**\***?<br>For example: experiencing constant thoughts about food, weight or your body.<br>**Hover pop-up (\*):** to a degree that is constant, upsetting and relentless. | **Pop-up added.** Stem and example unchanged. Asterisk and hover pop-up added to specify the intended degree (constant, upsetting and relentless). |
| **Item 4** | Do you feel anxious or distressed when you are not in control of your food?<br>(For example: when others cook or prepare food for you or when eating out.) | Do you feel anxious or distressed when you are not in control of your food **or exercise\***?<br>For example: when others cook or prepare food for you**,** when eating out**, or when not able to exercise in the way you normally would**<br>**Hover pop-up (\*):** The level of distress surpasses the level of awareness you may hold during pregnancy/post-partum regarding food safety and hygiene (e.g. unsafe foods, managing allergies, safe milk storage and preparation). | **Reworded; pop-up added.** “or exercise” added to the stem. Example extended to include being unable to exercise as usual. Hover pop-up added, specifying that the distress should exceed the awareness expected for food safety and hygiene in pregnancy and postpartum. |
| **Item 5** | Do you ever feel like you will not be able to stop eating or have lost control around food?<br>(For example: feeling that you have no control around food, that you binge eat or fear that you will binge eat). | Do you ever **fear or** feel **that** you will not be able to stop eating or have lost control around food?<br>For example: feeling that you have no control around food, that you binge eat or fear that you will binge eat. | **Reworded.** “fear or” added and “feel like” changed to “feel that”. Example unchanged. |
| **Item 6** | When you think you have eaten too much, do you do anything to make up for it?<br>(For example: skipping the next meal, going light on the next meal, working it off with exercise, purging via vomiting or taking laxatives, diuretics or diet pills). | When you think you have eaten too much, do you do anything to make up for it?<br>For example: **reducing your food intake, changing your exercise, engaging in compensation behaviours.** | **Example reworded.** Stem unchanged. Specific example behaviours (skipping or going light on the next meal, purging, laxatives, diuretics, diet pills) replaced with general categories. |
| **Response options** | 5-point scale for items 2–6: Never; A little bit; Sometimes; Quite a bit; All the time (scored 1–5).<br>Item 1: Worry and stress free; A bit problematic; Moderately problematic; Very problematic; Full of worry and stress (scored 1–5). | 5-point scale for items 2–6: Never; A little bit; Sometimes; Quite a bit; All the time.<br>Item 1: Worry and Stress free; A bit problematic; Moderately problematic; Very problematic; Full of worry and stress. | **Unchanged** for all six items. |

ARFID Avoidant/restrictive food intake disorder. *EDE-Q* Eating Disorders Examination Questionnaire. *IOI-SP* InsideOut Institute Screener for the Perinatal period

**Supplementary 4.** Outcomes and clinical advice These results will be presented at the completion of the screener on a website in the format of a self-check screening tool. The advice is not designed to be clinician-administered but assumes an individual is completing as self-assessment.

| **Result** | **Score** | **Advice/information provided to the individual** |
|---|---|---|
| **Monitor** | ≤15 | **Your results**<br>Based on your responses to this screener, your score suggests you are at low risk of an eating disorder at this time.<br>Pregnancy and the time after having a baby can be challenging. Some people may experience eating disorders, body image concerns, or emotional distress during this period. Because of this, we encourage you to complete the IOI-SP again if you notice any warning signs or changes in how you think, feel, or behave.<br>**Some warning signs to watch out for**<br>Some signs that may suggest you need extra support include:<br>• Thinking more often about food, eating, body weight, or body shape<br>• Feeling a stronger need to lose weight or avoid gaining weight<br>• Feeling out of control when eating<br>• Going for long periods without eating or eating much less than usual<br>• Feeling a stronger need to make up for eating or for not following a food-related rule<br>**Getting support**<br>No matter what your screening result is, it is important to seek support if you ever have any concerns. You may find it helpful to:<br>• Talk with your partner, family members, or trusted friends<br>• Speak with your GP (family doctor) or another healthcare professional<br>• Download your screening results and bring them to your appointment<br>• Read information on eating disorders in pregnancy and the postnatal period here:<br>COPE: Eating disorders during pregnancy \| COPE<br>CCI: Eating Disorders and Pregnancy<br>COD-ED: COD-ED Eating Disorders and Pregnancy |
| **Take action** | > 16 | **Your results**<br>Based on your responses to this screener, your score suggests you are at high-risk of an eating disorder or are experiencing symptoms of an eating disorder.<br>**Getting support**<br>**We strongly encourage you to make an appointment with a GP or other healthcare professional to access support and a comprehensive eating disorder assessment.**<br>You may also find it helpful to:<br>• Download the screener results and bring them to your appointment.<br>• Talk with people you trust, such as your partner, family members, or close friends, about how you have been feeling and the results of the screener.<br>• Go to InsideOut’s Treatment Service Database for more information on public and private eating disorder services that are available<br>• Explore InsideOut eClinic for eTherapy options.<br>• Read information on eating disorders in pregnancy and the postnatal period here:<br>COPE: Eating disorders during pregnancy \| COPE<br>CCI: Eating Disorders and Pregnancy<br>COD-ED: COD-ED Eating Disorders and Pregnancy |

*GP* general practitioner*. IOI-SP* InsideOut Institute Screener for the Perinatal period

## Notes

### Competing Interest Statement

The authors have declared no competing interest.

### Author Declarations

The study was conducted in accordance with the ethical approval granted by The University of Sydney Human Research Ethics Committee (2024/HE001604).

### Funding

- Sydney Health Partners Reproductive, Maternal and Newborn Health Clinical Academic Group (CAG)

## References

1. Ahrens KA, Palmsten K, Lipkind H et al (2023) Mental health within 24 months after delivery among women with common pregnancy conditions. J Womens Health 23(7):787–800. doi: 10.1089/jwh.2022.0367

2. Bannatyne AJ (2018) Disordered eating in pregnancy: the development and validation of a pregnancy-specific screening instrument. Bond University, Gold Coast.

3. Bannatyne AJ, McNeil E, Stapleton P et al (2021) Disordered eating measures validated in pregnancy samples: a systematic review. Eat Disord 29(4):421–446. doi: 10.1080/10640266.2019.1663478

4. Beating Eating Disorders (2015) The cost of eating disorders: social, health and economic impacts. PricewaterhouseCoopers. https://beat.contentfiles.net/media/documents/The_costs_of_eating_disorders_2015.pdf

5. Bryant E, Miskovic-Wheatley J, Touyz S et al (2021) Identification of high risk and early stage eating disorders: first validation of a digital screening tool. J Eat Disord 9(1):109. https:// doi: 10.1186/s40337-021-00464-y

6. Bryant E, Spielman K, Burton A et al (2024) Identifying eating disorders at the earliest opportunity: testing the reliability of an online eating disorder screener (IOI-S) in primary care and youth mental health settings. Early Intervention in Psychiatry. 2023;18. doi: 10.1111/eip.13486.

7. Burke NL, Demetrius J (2026) Toward health equity: eating disorder considerations in marginalized racial and ethnic groups. Psychiatr Clin North Am 49(1):167–181. doi: 10.1016/j.psc.2025.08.012

8. Burnette CB, Burt SA, Klump KL (2024) The ignored role of disadvantage in eating disorders. Trends Mol Med 30(4):305–307. doi: 10.1016/j.molmed.2023.11.006

9. Bye A, Shawe J, Bick D et al (2018) Barriers to identifying eating disorders in pregnancy and in the postnatal period: a qualitative approach. BMC Pregnancy Childbirth 18(1):114. doi: 10.1186/s12884-018-1745-x

10. Call CC, Jouppi RJ, Regal AL et a (2026) Eating disorders and subthreshold symptoms in pregnancy and the postpartum period: an overview of recent research and future directions for researchers and clinicians. Curr Psychiatry Rep 28(1):9. doi: 10.1007/s11920-025-01660-2

11. Chang JC, Dado D, Schussler S at el (2012) In person versus computer screening for intimate partner violence among pregnant patients. Patient Educ Couns 88(3):443–448. doi: 10.1016/j.pec.2012.06.021

12. Çiçekoğlu Öztürk P, Taştekin Ouyaba A (2024) Prevalence and related factors of eating disorders in pregnancy: a systematic review and meta-analysis. Arch Gynecol Obstet 309(2):397–411. doi: 10.1007/s00404-023-07051-3

13. Claydon EA, Lilly CL, Ceglar JX et al (2022) Development and validation across trimester of the Prenatal Eating Behaviors Screening tool. Arch Womens Ment Health 25:705–716. doi: 10.1007/s00737-022-01230-y

14. Cohen JF, Korevaar DA, Altman DG et al (2016) STARD 2015 guidelines for reporting diagnostic accuracy studies: explanation and elaboration. BMJ Open 6(11):e012799. doi: 10.1136/bmjopen-2016-012799

15. Doley JR, Hart LM, Stukas AA et al (2017) Interventions to reduce the stigma of eating disorders: a systematic review and meta-analysis. Int J Eat Disord 50(3):210–230. doi: 10.1002/eat.22691

16. Dunford A, Vanderkruik R, Dechant E (2026) Eating disorders in the perinatal period: review and recommendations. Curr Treat Options Psych 13(1):14. 10.1007/s40501-026-00385-0

17. Dutta S, Deshmukh P (2022) Association of eating disorders in prenatal and perinatal women and its complications in their offspring. Cureus 14(11):e31429. doi: 10.7759/cureus.31429

18. Ecob C, Smith DM, Tsivos Z et al (2025) A systematic review of the clinical practice guidelines for the assessment, management and treatment of eating disorders during the perinatal period. BMC Pregnancy Childbirth 25(1):82. doi: 10.1186/s12884-024-06995-x.

19. Emmanuel R, Joseph B, Rahman MA (2026) Access to mental health services by culturally and linguistically diverse (CALD) communities in Australia: a scoping review. Int J Ment Health 55(2):265–293. 10.1080/00207411.2025.2543703

20. Fairburn CG (2008) Cognitive behavior therapy and eating disorders: Guilford Press, New York.

21. Guo Y, Kopec JA, Cibere J et al (2016) Population survey features and response rates: a randomized experiment. Am J Public Health 106(8):1422–1426. doi: 10.2105/AJPH.2016.303198

22. Hambleton A, Pepin G, Le A et al (2022) Psychiatric and medical comorbidities of eating disorders: findings from a rapid review of the literature. J Eat Disord 10(1):132. doi: 10.1186/s40337-022-00654-2

23. Hazzard VM, Loth KA, Hooper L et al (2020) Food insecurity and eating disorders: a review of emerging evidence. Curr Psychiatry Rep 22(12):74. doi: 10.1007/s11920-020-01200-0

24. Lenert L, Rheingold AA, Simpson KN et al (2024) Electronic health record-based screening for intimate partner violence: a cluster randomized clinical trial. JAMA Netw Open 7(8):e2425070. https:// doi:10.1001/jamanetworkopen.2024.25070

25. Maguire S, Pepin G, Calvert S et al (2026) Let’s Co! The how-to of working within a co-production framework to devise, design and execute collaborative multisite clinical trials. Br J Clin Psychol 65(4):1326–1340. doi: 10.1111/bjc.70017

26. Mah B, Cibralic S, Hanna J et al (2021) Outcomes for infants whose mothers had an eating disorder in the perinatal period: A systematic review of the evidence. J Eat Disord 54(12):2077–2094. doi: 10.1002/eat.23612

27. Mokkink LB, Herbelet S, Tuinman PR et al (2025) Content validity: judging the relevance, comprehensiveness, and comprehensibility of an outcome measurement instrument - a COSMIN perspective. J Clin Epidemiol 185:111879. doi: 10.1016/j.jclinepi.2025.111879

28. Molloy N, Kilcoyne I, Belcher H et al (2025) Exploring the involvement of people with lived experience of mental disorders in co-developing outcome measures: a systematic review. Lancet Psychiatry 12(2):140–152. doi: 10.1016/S2215-0366(24)00376-6

29. Nagata JM, Ganson KT, Austin SB (2020) Emerging trends in eating disorders among sexual and gender minorities. Curr Opin Psychiatry 33(6):562–567. doi: 10.1097/YCO.0000000000000645

30. Pettersson CB, Zandian M, Clinton D (2016) Eating disorder symptoms pre- and postpartum. Arch Womens Ment Health 19(4):675–680. doi: 10.1007/s00737-016-0619-3

31. Reilly N, Adams K, Grant M et al (2026) Digital perinatal mental health screening and psychosocial assessment using iCOPE: experiences and insights from healthcare providers. Midwifery 158:104819. doi:10.1016/j.midw.2026.104819

32. Scroggins JK, Reuter-Rice K, Brandon D et al (2024) Maternal psychological symptom trajectories from 2 to 24 months postpartum: a latent class growth analysis. Nurs Res 73(3):178–187. doi: 10.1097/NNR.0000000000000713

33. Shakespeare J, Blake F, Garcia J (2003) A qualitative study of the acceptability of routine screening of postnatal women using the Edinburgh Postnatal Depression Scale. Br J Gen Pract 53(493):614– 619.

34. Stephens J, Ellis A, Roberts S et al (2025) Disordered eating instruments in the pregnancy cohort: a systematic review update. Eat Disord 33(4):512–536. doi: 10.1080/10640266.2024.2386469

35. Wall PL, Fassnacht DB, Fabry E et al (2024) Understanding stigma in the context of help-seeking for eating disorders. J Eat Disord. 2024;12(1):126. doi: 10.1186/s40337-024-01086-w

36. Williams-Ridgway A, McGowan R, McNeil S et al (2025) Eating disorders in minority ethnic populations in Australia, Canada, Aotearoa New Zealand and the UK: a scoping review. J Eat Disord 13(1):8. doi: 10.1186/s40337-024-01173-y

37. Zhang Y, Lu M, Yi Y et al (2024) Influence of maternal body mass index on pregnancy complications and outcomes: a systematic review and meta-analysis. Front Endocrinol 2024;15:1280692. doi: 10.3389/fendo.2024.1280692

38. Wiering B, de Boer D, Delnoij D (2017) Patient involvement in the development of patient-reported outcome measures: a scoping review. Health Expect. 2017;20(1):11–23. doi: 10.1111/hex.12442

